# A Sensor-Based Haptic Feedback System for Real-Time Monitoring of Cervical Posture During Ophthalmic Exams

**DOI:** 10.64898/2026.12.05.26369620

**Authors:** Ryan Park, Rohith Erukulla, Daniel E. Maidana

## Abstract

Ophthalmologists often assume uncomfortable neck positions, particularly when using the binocular indirect ophthalmoscope, leading to a high incidence of occupational musculoskeletal pain. There is a need for a validated method to measure and address ergonomic stress experienced by eye providers. To address this limitation, we designed a modified binocular indirect ophthalmoscope incorporating a Teensy 4.1 microcontroller connected to two MPU9250 IMU sensors to independently measure the yaw, pitch, and roll of the head and torso, enabling measurement of the neck angle via subtraction. To validate this prototype, we assessed the agreement of measured head and torso 3-axis angles. To provide feedback on neck posture, we added a 3-axis haptic feedback system using three vibration motors corresponding to the three rotational axes. Our verification strategy demonstrated high agreement between known and measured head and torso angles. Mean haptic activation-command latency was 10.4 ± 5.9 ms across 60 threshold-crossing trials, with all measured latencies below the predefined 300-ms requirement. These findings support the feasibility of a wearable multi-axis system to detect potentially harmful neck positions and provide targeted feedback during indirect ophthalmoscopy. Future studies are needed to validate the efficacy of haptic feedback in reducing neck strain among eye providers.

## 1. Introduction

Ophthalmologists are routinely exposed to ergonomic stress during clinical and surgical care. Common ophthalmic activities, including slit-lamp examination, binocular indirect ophthalmoscopy, and operating-microscope use, can require sustained or repetitive non-neutral head and neck positions. Slit-lamp use, for example, has been shown to promote forward head posture, which may increase the risk of cervical discomfort and injury (Wasserman et al 2022). Work-related musculoskeletal disorders (WMSDs) are consequently common among ophthalmologists, with the neck, lower back, and shoulders among the most frequently affected anatomical regions (Dhimitri et al 2005; Hyer et al 2015; Diaconita et al 2019; Xie et al 2026). A recent systematic review and meta-analysis of 6,691 ophthalmologists estimated that 70% experience musculoskeletal pain and that 41% experience neck pain specifically (Watt et al 2026).

The consequences of these disorders extend beyond physician discomfort. In a recent scoping review, WMSDs among ophthalmologists were associated with lost work productivity, restriction of surgical scope of practice, and early retirement, with reported rates of up to 72%, 9%, and 13.4%, respectively (Xie et al 2026). Cervical spine disease may also result in substantial morbidity; the review identified reports in which up to 7.6% of ophthalmologists required spine surgery. These occupational effects have potential implications for physician well-being, career longevity, and the delivery and sustainability of ophthalmic care (Xie et al 2026).

Despite this burden, active monitoring and real-time correction of cervical posture remain limited in ophthalmic practice. Existing approaches have demonstrated that wearable sensors can monitor posture during ophthalmic examinations (Chang 2017; Tee et al 2020). However, previously described systems have important limitations in their ability to directly quantify cervical position. Single-sensor systems measure head or torso orientation without simultaneously accounting for the position of the head relative to the torso (Chang 2017; Tee et al 2020). This distinction is particularly important during ophthalmic activities such as binocular indirect ophthalmoscopy, during which both head and torso position may change throughout the examination. Prior approaches have also been limited in the neck movements measured and the corrective feedback provided, either monitoring posture without real-time corrective feedback or evaluating primarily forward and backward head movement while providing audio or visual alerts (Chang 2017; Tee et al 2020). Thus, there remains a need for a system capable of dynamically measuring cervical position relative to the torso across all three rotational axes while providing immediate feedback when predefined neck-angle thresholds are exceeded.

To address these limitations, we developed a wearable dual-sensor system that measures cervical posture independently of torso orientation across three rotational axes: yaw (side-to-side head rotation), pitch (forward and backward neck bending), and roll (side-to-side neck bending toward the shoulders). The system provides axis-specific haptic feedback when predefined neck-angle thresholds are exceeded. The objective of the present study was to develop the system according to predefined functional and technical requirements and to verify its measurement accuracy, haptic-feedback functionality, response latency, weight, and battery performance. We hypothesized that the prototype would measure head and torso orientation within a predefined 3° error threshold and activate axis-specific haptic feedback within 300 ms of a threshold breach.

## 2. Materials and Methods

This prototype was developed as part of a prospective observational study conducted at the Illinois Eye and Ear Infirmary. The study was conducted in accordance with the Declaration of Helsinki and approved by the Institutional Review Board of the University of Illinois Chicago (STUDY2024-1340; approved 26 November 2024). Written informed consent was obtained from all participants. This section describes the Product Requirements Document (PRD) for the prototype.

### 2.1 Project Overview

We designed a wearable device that measures a clinician’s neck posture in real time and delivers haptic feedback when neck positions exceed predetermined thresholds. Its design is intended to address the high incidence of musculoskeletal neck pain among ophthalmologists.

### 2.2 Problem Statement

Ophthalmologists frequently adopt sustained, uncomfortable neck postures during indirect ophthalmoscopy, contributing to chronic occupational neck pain. Existing methods for analyzing and correcting neck posture in clinical settings are limited, and there is no validated, low-friction tool that both measures ergonomic stress and intervenes in real time.

### 2.3 Target Users

Eye providers are the primary users and beneficiaries of this device. It is intended to monitor neck posture and provide real-time haptic feedback in response to excessive neck angles, with the goal of potentially reducing neck strain. Occupational health researchers studying clinician ergonomics are secondary users.

### 2.4 Functional Requirements

The device must meet several basic functional requirements to satisfy user needs (see Table 1). The device must be able to independently measure yaw, pitch, and roll of both the head and torso in order to isolate the neck angle by subtracting the position of the torso from the position of the head. The device must trigger distinct vibration motors for each axis to provide haptic feedback to the user when the neck angle exceeds predefined, configurable discomfort thresholds. The device must be able to operate continuously through a clinical session while also recording posture data for later review.

**Table 1.** Functional Requirements. This table summarizes the functional requirements established for the proposed device and their respective priorities. Requirements essential to the core function of the device were classified as “must,” desirable functions that were not essential for basic operation were classified as “should,” and additional functions that could further improve device utility were classified as “could.”

| **ID** | **Requirement** | **Priority** |
|---|---|---|
| FR-1 | Measure yaw, pitch, and roll of both the head and torso independently | Must |
| FR-2 | Compute neck angle by subtracting torso orientation from head orientation | Must |
| FR-3 | Trigger a distinct vibration motor for each axis (yaw, pitch, roll) when its threshold is exceeded | Must |
| FR-4 | Allow configurable angle thresholds per axis | Should |
| FR-5 | Operate continuously through a clinical session without recalibration | Should |
| FR-6 | Log posture data for later review | Could |

### 2.5 Non-Functional Requirements

#### Accuracy

Angular measurement error must remain within ±3° during verification testing. The angle of the neck in three directions (yaw, pitch, and roll) must be accurately measured, distinguishing head from back movement. Neck posture during indirect ophthalmoscopy often varies by tens of degrees, so an error within 3° represents a fraction of that variation while providing a practical engineering target for the prototype.

#### Latency

A maximum delay of 300 ms from an angular threshold breach to haptic feedback was selected as an engineering design target. The present verification measured activation-command latency as one component of this delay. Prior studies of vibrotactile feedback have emphasized the importance of minimizing latency for concurrent motor feedback, with response times below approximately 250–300 ms considered desirable for time-sensitive motor and postural applications (Bao et al 2019; Lim et al 2022). Accordingly, 300 ms was selected as a conservative upper bound for the prototype’s haptic activation latency.

#### Comfort

Device weight and sensor placement must not impair normal head movement during ophthalmoscopy. The indirect ophthalmoscope (Keeler Vantage Plus LED, SKU LOIOOKEVANPLWSFG) utilized in our clinic weighs 596 grams. Studies have shown that the just noticeable difference for resting weight (as opposed to actively lifted weight) is approximately 10%, meaning that the body will not notice an increase in resting weight if the change is less than 10% of the current weight (Gescheider 1997). Therefore, in order for the device to be comfortable when attached to the indirect ophthalmoscope on the wearer’s head, the part of the device connected to the head/ophthalmoscope must weigh less than 10% of the ophthalmoscope’s weight (less than 59.6 grams) such that no weight increase is noticed upon attaching the device to an indirect ophthalmoscope. However, weight alone does not establish comfort, which may also depend on component placement, balance, and wiring.

#### Power

Battery life sufficient for at least 10 hours. The device is intended for use in the clinical setting, and the average clinic day lasts 9–10 hours. Therefore, to ensure the device remains fully operational, it must have enough battery life to last at least 10 hours.

#### Safety

No components that pose electrical, thermal, or sterility risk in a clinical environment. The device is intended for use in the clinical setting and will be in the proximity of healthcare providers and patients. Therefore, all components in the device must provide minimal to zero risk of injury or infection of the clinician or patients.

### 2.6 Technical Design Summary

The device consists of a Teensy 4.1 microcontroller (Sparkfun, SKU DEV-20359) programmed using Arduino IDE version 2.3.10 (Arduino, Lugano, Switzerland) and connected to two MPU9250 (HiLetgo, model 3-01-0876) inertial measurement units (IMUs), with one MPU9250 mounted to the head (MPU1) via the indirect ophthalmoscope and the other mounted to the participant’s torso (MPU0) via a body harness at the mid-thoracic level. The system was configured for 10-Hz posture recording during routine operation. The device is programmed to calibrate upon startup to ensure accuracy before recording measurements. Before each use, the IMUs are calibrated using a standardized protocol. After connecting the system via USB to a 2200-mAh Energize Portable Power Bank (4imprint, item no. 128421) to activate the device, MPU0 is held flat and still until the LED on the Teensy 4.1 turns on. It is then moved in a figure-8 motion until the LED turns off to calibrate the on-board magnetometer for yaw measurement. The same process is repeated for MPU1. About two seconds later, the LED turns on again to indicate the start of yaw drift correction. During this phase, both sensors are held completely still while the LED flashes for about 15 seconds. This process allows the device to calculate the drift in yaw and apply a correction, under the assumption that drift in yaw occurs at a gradual and consistent linear rate. The device is then paused by pressing a programmed switch until ready for testing.

The neck angle was calculated by subtracting the rotational position of MPU0 from the position of MPU1: θ_neck_=θ_head_−θ_torso_. Neck angle readings were recorded as text files saved to a microSD card connected to the Teensy 4.1 microcontroller. To provide feedback on excessive neck postures, the prototype incorporates three haptic feedback motors interfaced with the microcontroller (Fig. 1). Each vibration motor is assigned to a single axis of neck motion: yaw, pitch, or roll. The yaw vibration motor is placed at the top of the head, the pitch motor on the side of the head, and the roll motor on the occiput, aligning with the axes of rotation. Threshold values were programmed into the Teensy 4.1 microcontroller based on predetermined or user-defined ergonomic limits. When the calculated neck angle exceeds the threshold for a particular axis, the corresponding vibration motor is activated, alerting the user to excessive neck rotation without interrupting clinical workflow. The haptic feedback system is designed to provide immediate, intuitive posture correction cues while avoiding the distractions associated with visual or audible alarms. This approach allows eye providers to maintain focus on patient examinations while receiving tailored ergonomic feedback in real time. The source code used for sensor acquisition, calibration, neck angle calculation, data logging, and haptic feedback control is provided as Supplementary File S1.

**Fig. 1.**
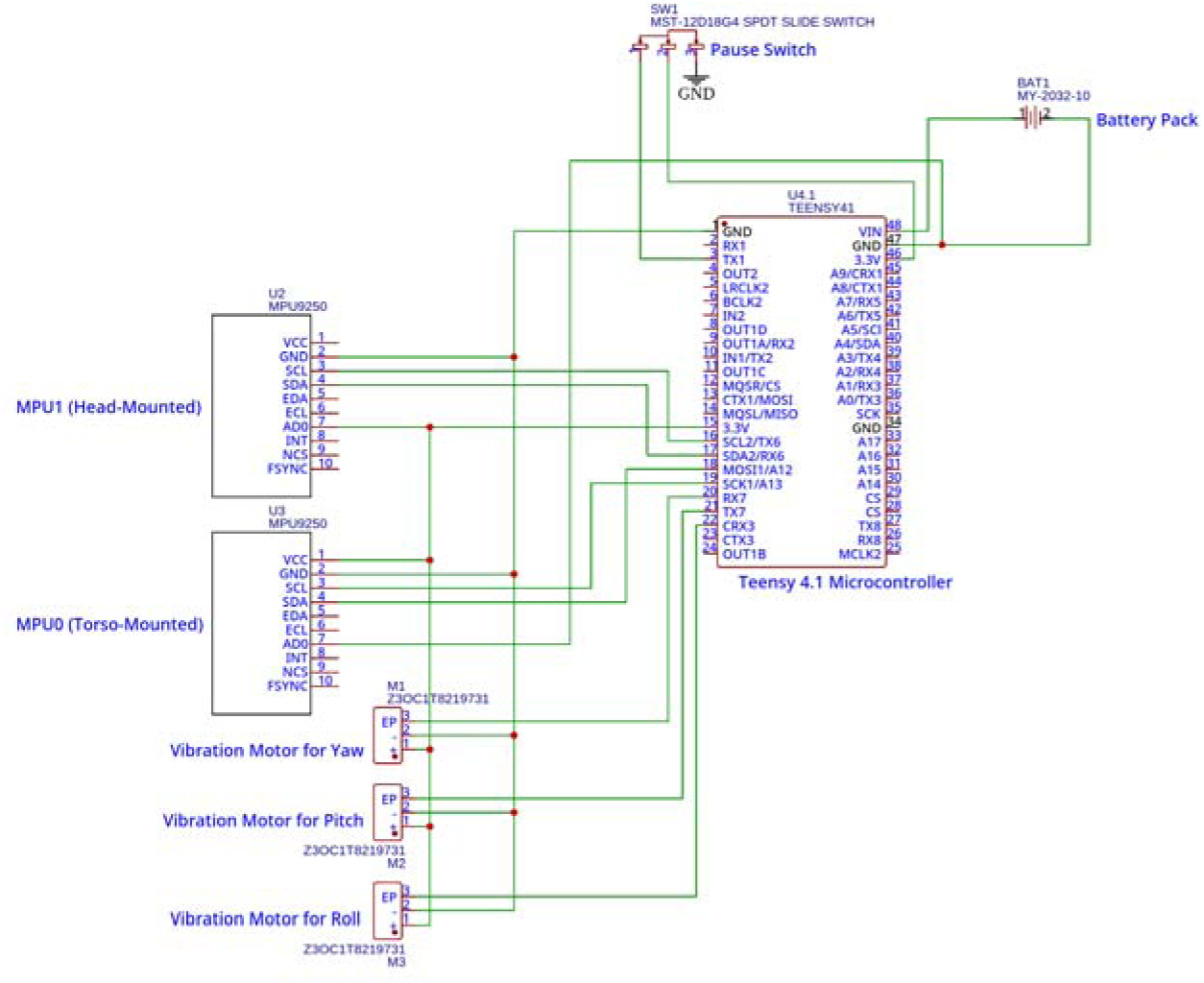
Schematic of Device. Three haptic feedback motors and two MPU9250 sensors are interfaced with a Teensy 4.1 via separate digital input pins. There is an SPDT switch with its own input pin that is programmed to pause all readings when the input voltage is HIGH.

**Fig. 2.**
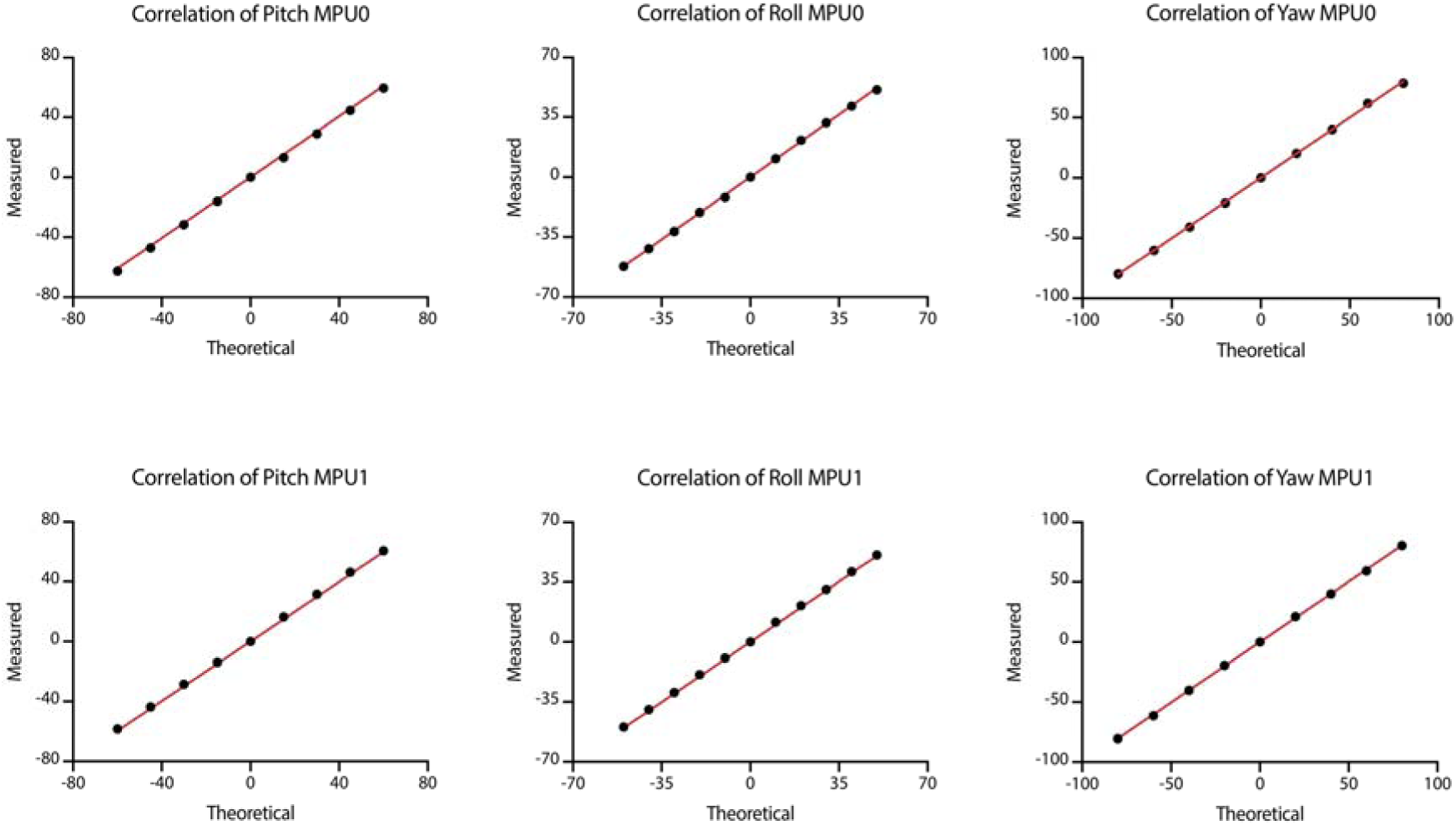
Correlation Between Teensy-Measured Angle and Digital Angle Gauge. Scatter plot comparing angles measured by the Teensy 4.1 device with those measured by a digital angle gauge across all test positions. The plot demonstrates strong linear agreement between the two measurement methods.

### 2.7 Prototype Verification Testing

Angular measurement accuracy for pitch and roll was assessed separately for each MPU9250 sensor using a digital angle gauge (Klein Tools, model 935DAG, specified accuracy ±0.2°) mounted alongside the sensor on a 360° rotating ball-head camera mount, while accuracy for yaw was assessed using a stainless-steel protractor with a 0-180° scale and 1° graduations. Sensors were calibrated using the protocol described above. For each test, one MPU9250 sensor and the angle gauge were mounted together and positioned at 0°. The mount was then rotated through the reference angular range for each axis: −80° to +80° in 20° increments for yaw, −60° to +60° in 15° increments for pitch, and −50° to +50° in 10° increments for roll. At each predetermined position, the mount was stopped, and readings from both the angle gauge and the sensor were recorded. This procedure was performed separately for MPU0 and MPU1.

Verification of the device’s haptic feedback mechanism was conducted with the device worn by a user. The user moved their head along each rotational axis to cross the preset ±30° thresholds 20 times per axis (60 trials total). To improve latency measurement resolution, the firmware sampling loop was increased to approximately 100 Hz, and threshold-crossing time was estimated by linear interpolation between consecutive angular measurements immediately preceding and following the threshold crossing. Haptic activation-command time was recorded using the Teensy 4.1 microsecond-resolution timer when the software issued the command to activate the corresponding vibration motor. Threshold-crossing time, activation-command time, and calculated latency were recorded to a text file stored on the microSD card. Haptic activation-command latency was defined as the elapsed time between the interpolated threshold crossing and issuance of the corresponding motor activation command. Mean latency was calculated for each rotational axis and across all trials.

Verification of the weight of the head-mounted portion of the device against the predefined comfort criterion was performed by weighing MPU1 on a balance with a resolution of 0.01 g.

### 2.8 Statistical Analyses

Statistical analyses were conducted using Prism version 10 (GraphPad Software, San Diego, CA) and Microsoft Excel (Microsoft, Redmond, WA). Agreement between reference and sensor-measured angles was evaluated using correlation and Bland–Altman analyses. Differences between reference and sensor-measured angles were calculated as reference minus sensor and are presented as mean bias ± standard deviation (SD). Bland–Altman limits of agreement were calculated as mean bias ± 1.96 SD. Differences in mean latency among yaw, pitch, and roll were evaluated using one-way analysis of variance (ANOVA), with statistical significance defined as p < 0.05.

## 3. Results

### 3.1 The Device Meets Basic Functional and Utility Requirements

During accuracy verification (see below), the device was confirmed to be capable of measurement of yaw, pitch, and roll (FR-1) as well as computation of neck angle by subtracting torso orientation from head orientation (FR-2). The device has functional haptic feedback motors (FR-3) and has configurable angle thresholds (FR-4) as evidenced by haptic feedback verification (see below). Therefore, the device meets all the basic functional requirements that are absolutely necessary. The weight of MPU1 (head-mounted sensor) was determined to be 5.00 grams, falling below the predefined weight threshold. However, this measurement did not include the other head-mounted components, and further assessment of the complete assembly is required to evaluate the overall weight and comfort of the device. Furthermore, through keeping the device continuously on, it was determined that the battery life of the device is 11 hours, satisfying the power requirement.

### 3.2 The Dual Sensors Demonstrate Low Mean Differences from Reference Measurements

For the MPU0, the yaw, pitch, and roll correlation was r = 0.99 and R^2^ = 0.99 (p < 0.0001); r = 0.99 and R^2^ = 0.99 (p < 0.0001); r = 0.99 and R^2^ = 0.99 (p < 0.0001), respectively. The mean difference for the yaw, pitch, and roll was 0.12 ± 0.98 degrees [-1.81 to 2.05 degrees]; 1.25 ± 0.91 degrees [-0.535 to 3.03]; 0.150 ± 1.56 degrees [-2.90 to 3.20], respectively. Values in brackets indicate the 95% limits of agreement.

For the MPU1, the yaw, pitch, and roll correlation was r = 0.99 and R^2^ = 0.99 (p < 0.0001); r = 0.99 and R^2^ = 0.99 (p < 0.0001); r = 0.99 and R^2^ = 0.99 (p < 0.0001), respectively. The mean difference for the yaw, pitch, and roll was 0.053 ± 0.78 degrees [-1.48 to 1.58 degrees]; -1.13 ± 0.52 degrees [-2.16 to –0.102]; -0.745 ± 0.47 degrees [-1.66 to 0.17], respectively. Values in brackets indicate the 95% limits of agreement.

Therefore, verification testing demonstrated close agreement between sensor measurements and reference angle-gauge measurements (Figs. 3 and 4). All individual measurement differences remained within the predefined ±3° accuracy threshold, with a maximum absolute difference of 2.72°. The upper Bland–Altman limits of agreement slightly exceeded 3° for MPU0 pitch (3.03°) and roll (3.20°).

**Fig. 3.**
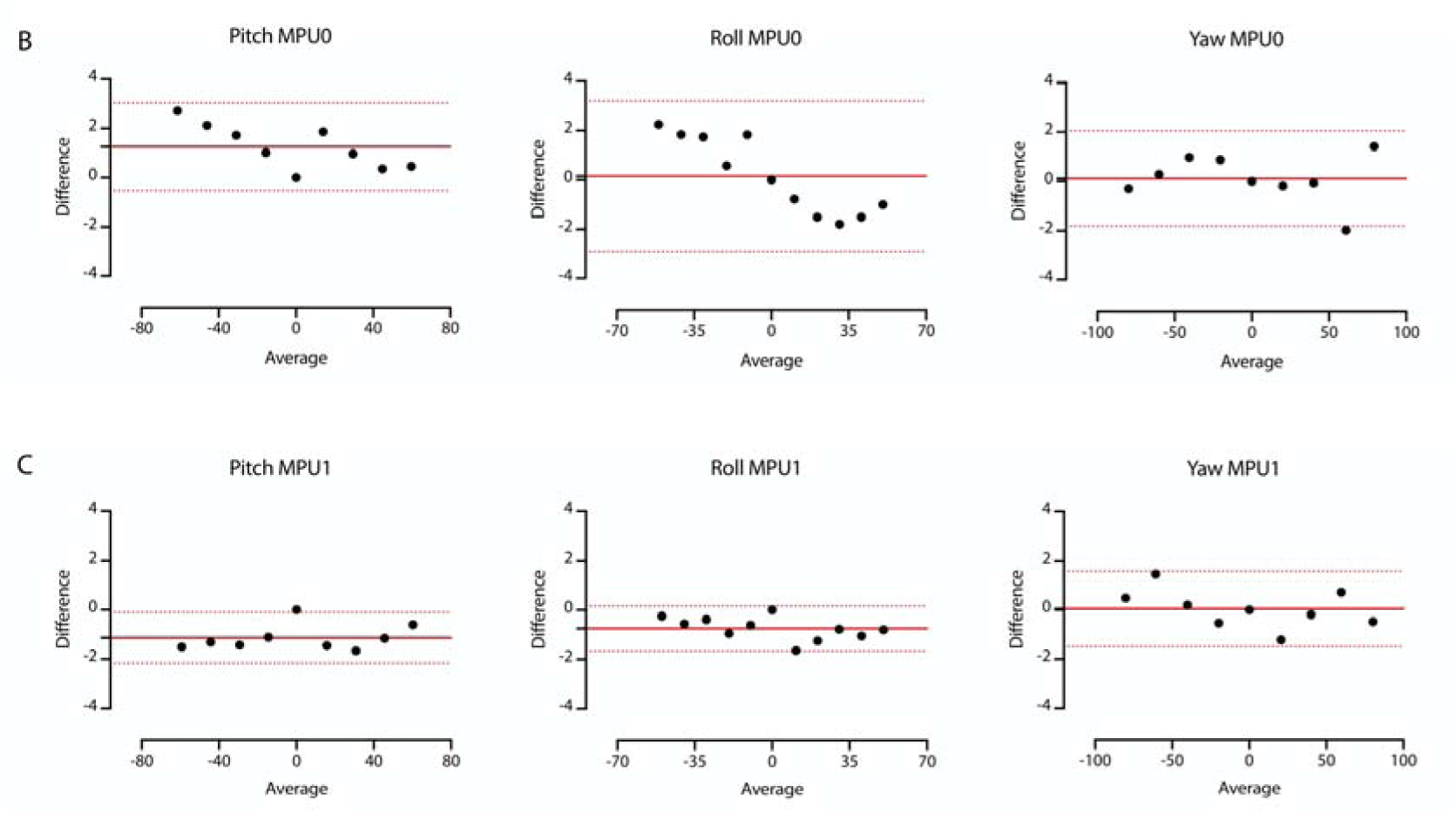
Bland-Altman Analysis of Teensy-Measured Angle versus Digital Angle Gauge. Differences were calculated as reference minus sensor and plotted against the mean of the two measurements at each test position. The mean difference (bias) is indicated by a horizontal line, and dashed lines represent the 95% limits of agreement (mean ± 1.96 SD).

**Fig. 4.**
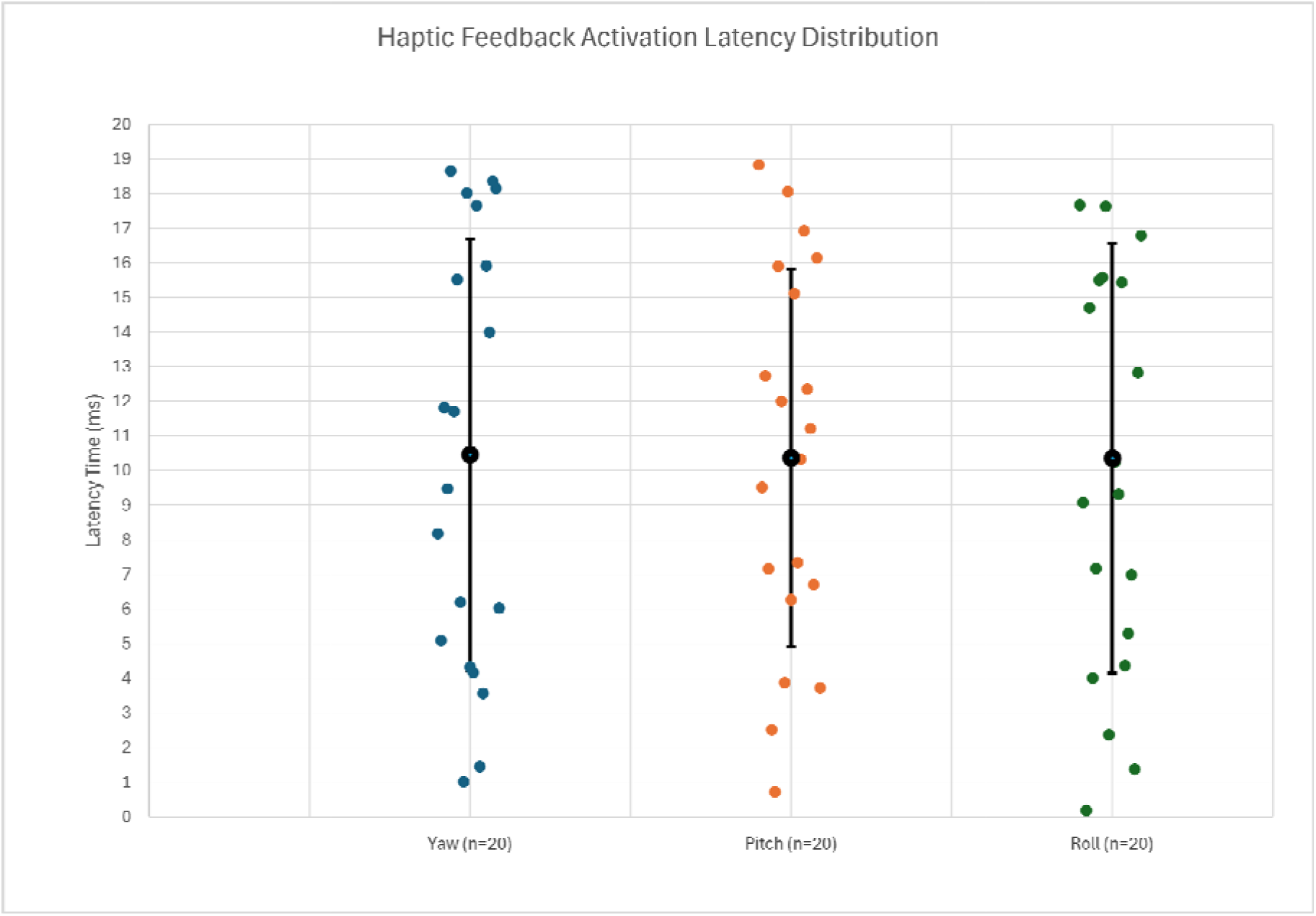
Haptic Feedback Verification by Rotational Axis. Individual points represent 20 threshold-crossing trials for each axis. Latency was defined as the elapsed time between the interpolated ± 30° angular threshold crossing and issuance of the corresponding haptic motor activation command. Larger markers and error bars represent mean ± SD. Mean latency was 10.5 ± 6.2 ms for yaw, 10.4 ± 5.5 ms for pitch, and 10.4 ± 6.2 ms for roll.

### 3.3 Haptic Activation Commands Occur Within 300 Milliseconds of Threshold Breaches

Each vibration motor was observed to activate when the calculated angle exceeded the preset ±30° threshold for its corresponding axis. Across 60 threshold-crossing trials performed using an approximately 100-Hz sampling loop, mean activation-command latency was 10.4 ± 5.9 ms. Mean latency was 10.5 ± 6.2 ms for yaw, 10.4 ± 6.2 ms for roll, and 10.4 ± 5.5 ms for pitch. No statistically significant difference was detected among axes (one-way ANOVA, F(2,57) = 0.002, p = 0.998). All measured activation-command latencies were below 300 ms. These measurements characterize the interval between an interpolated angular threshold crossing and issuance of the motor activation command; physical vibration onset was not instrumentally measured.

## 4. Discussion

Our findings demonstrate that the use of two IMUs allows neck motion to be measured independently of overall body posture by calculating head orientation relative to torso orientation. Individual-sensor testing demonstrated that all observed measurement differences remained within ±3° across the tested angular ranges. Verification testing also confirmed the basic functionality of the device’s neck-position measurement and feedback capabilities. Together, these findings demonstrate the technical feasibility of applying wearable motion-sensing technology to ophthalmic ergonomics.

There are several features of this device that distinguish it from previously described neck strain-sensing devices. Prior systems have often relied on a single inertial sensor placed on either the head or torso, reducing their ability to distinguish neck motion from whole-body movement. By using separate sensors for the head-mounted indirect ophthalmoscope and the upper torso, the device estimates neck position in the yaw, pitch, and roll axes by subtracting torso orientation from head orientation. This dual-sensor architecture allows for a more anatomically meaningful assessment of neck posture while remaining compact enough for routine outpatient clinical use. Furthermore, integration of a standardized calibration protocol, magnetometer correction, and software-based yaw drift compensation improves measurement stability without needing specialized external tracking equipment.

An additional innovation of our device is the incorporation of real-time and user-defined haptic feedback. Many existing ergonomic monitoring systems are passive, requiring posture data to be reviewed after completion of a task. In contrast, our device was designed to provide immediate axis-specific feedback whenever neck position exceeds set thresholds. Haptic feedback was preferred over visual/auditory feedback with the goal of minimizing distraction during patient exams and providing intuitive alerts without interrupting clinic workflow. Further studies are required to evaluate these potential benefits. Although the current study verified basic functionality of the haptic feedback system, future studies are required to determine whether this feedback allows for significant improvements in neck posture during clinical practice.

It is also crucial to note that ophthalmology is not the only field that reports musculoskeletal strain due to practice-related poor posture. Surgeons of many other specialties often encounter poor neck/back posture while operating. A survey of orthopedic surgeons in western New York found that 77% of respondents reported back pain, while 74% reported neck pain (Lucasti et al 2022). Similarly, a systematic review found that the use of loupes, open surgery, and excessive neck flexion over 30 degrees were associated with cervical dysfunction (O’Reilly et al 2024). The underlying sensing and feedback architecture may also be adaptable to ergonomic monitoring in procedural specialties beyond ophthalmology.

Several limitations should be acknowledged. Haptic feedback system verification was limited to confirmation of the vibration motor activity at predetermined thresholds rather than evaluating how the feedback impacted the frequency of threshold breaches and other parameters of neck strain; additional validation is required to demonstrate reductions in neck strain attributable to haptic feedback. The lack of direct assessment of human outcomes also limited our ability to evaluate the practical effectiveness and generalizability of the device across demographic factors such as sex, gender, and age. Furthermore, the current prototype relies on wired connections between components, which may reduce convenience compared with wireless implementations. Finally, accuracy verification was performed for each sensor independently rather than for the calculated neck angle. Errors from both sensors may contribute to the final measurement, and subtraction of the corresponding orientation angles may introduce additional error during combined movements. Further testing is required to directly assess relative neck-angle accuracy.

Although the system shows acceptable measurement accuracy for ergonomic monitoring, additional optimization of sensor packaging, power consumption, and automated calibration could further improve usability in routine clinical practice. Another key limitation is that the device’s measurements (especially in the yaw direction) can drift over time due to accumulation of inaccuracies. Obtaining higher-quality position sensors or exploring new calibration techniques may be useful for addressing this limitation. Finally, the measurements of the device vary based on where exactly along the cervical/thoracic spine the sensors are placed; optimization of the placement to best measure neck strain is required. Future studies should therefore evaluate sensor placement and measurement performance across a larger group of users and during a broader range of ophthalmic examination tasks.

## 5. Conclusions

This study presents the development and technical verification of a wearable dual-IMU prototype for neck-posture monitoring and axis-specific haptic feedback during indirect ophthalmoscopy. Individual-sensor testing demonstrated mean biases below 3° in absolute magnitude across the tested axes. Feedback testing confirmed motor activation at predefined angular thresholds, with a mean activation-command latency of 10.4 ± 5.9 ms under the approximately 100-Hz test configuration. These findings support the technical feasibility of the prototype. Further studies are needed to characterize relative neck-angle accuracy, measurement stability during prolonged use, and the effects of feedback on posture, discomfort, and occupational neck strain.

## Acknowledgements

Not applicable.

## Author Contributions

Conceptualization, R.P., R.E. and D.E.M.; methodology, R.P., R.E. and D.E.M.; software, R.P., R.E. and D.E.M.; validation, R.P., R.E. and D.E.M.; formal analysis, R.P., R.E. and D.E.M.; investigation, R.P., R.E. and D.E.M.; data curation, R.P., R.E. and D.E.M.; writing—original draft preparation, R.P., R.E. and D.E.M.; writing—review and editing, R.P., R.E. and D.E.M.; visualization, R.P., R.E. and D.E.M.; supervision, D.E.M.; project administration, D.E.M. All authors have read and agreed to the submitted version of the manuscript.

## Declaration of Generative AI Use

The authors report generative AI was not used in their research or preparation of this manuscript.

## Data Availability Statement

The data presented in this study are available from the corresponding author upon reasonable request. The source code used to operate the prototype is provided as Supplementary File S1.

## References

Bao T, Carender W J, Kinnaird C, Barone V J, Peethambaran G, Whitney S L, Kabeto M, Seidler R D and Sienko K H 2019 Vibrotactile display design: Quantifying the importance of age and various factors on reaction times PLoS One 14 e0219737 (doi: 10.1371/journal.pone.0219737)

Chang B J 2017 Neck posture recording and warning device US Patent Application Publication US 2017/0345274 A1, 30 November 2017

Dhimitri K C, McGwin G Jr, McNeal S F, Lee P, Morse P A, Patterson M, Wertz F D and Marx J L 2005 Symptoms of musculoskeletal disorders in ophthalmologists *Am*. J. Ophthalmol. 139 179–181 (doi: 10.1016/j.ajo.2004.06.091)

Diaconita V, Uhlman K, Mao A and Mather R 2019 Survey of occupational musculoskeletal pain and injury in Canadian ophthalmology *Can*. J. Ophthalmol. 54 314–322 (doi: 10.1016/j.jcjo.2018.06.021)

Gescheider G A 1997 Psychophysics: The Fundamentals 3rd edn (New York: Psychology Press)

Hyer J N, Lee R M, Chowdhury H R, Smith H B, Dhital A and Khandwala M 2015 National survey of back & neck pain amongst consultant ophthalmologists in the United Kingdom *Int*. Ophthalmol. 35 769–775 (doi: 10.1007/s10792-015-0036-z)

Lim S B, Horslen B C and D’Souza C 2022 Vibrotactile feedback in virtual motor learning: A systematic review Appl. Ergon. 101 103694 (doi: 10.1016/j.apergo.2022.103694)

Lucasti C, Maraschiello M, Slowinski J and Kowalski J 2022 Prevalence of back and neck pain in orthopaedic surgeons in Western New York *JAAOS Glob*. Res. Rev. 6 e21.00252 (doi: 10.5435/JAAOSGlobal-D-21-00252)

O’Reilly K, McDonnell J M, Ibrahim S, Butler J S, Martin-Smith J D, O’Sullivan J B and Dolan R T 2024 Biomechanical and ergonomic risks associated with cervical musculoskeletal dysfunction amongst surgeons: a systematic review Surgeon 22 143–149 (doi: 10.1016/j.surge.2024.04.003)

Tee K S, Low E, Tony W, Mohd Khialdin S, Pusppanathan J B, Soon C F and Sam T H 2020 A posture monitoring system with IMU for ophthalmologist while operating the slit lamp *Indones*. J. Electr. Eng. Comput. Sci. 18 1262–1269 (doi: 10.11591/ijeecs.v18.i3.pp1262-1269)

Watt H, Salimi A, Karam M, Alik M, Abu Osba A, Ahmad S, Gupta R and Saheb H 2026 Is ophthalmology a pain-free career? A systematic review and meta-analysis of musculoskeletal pain among ophthalmologists Can. J. Ophthalmol. 61 1132–1143 (doi: 10.1016/j.jcjo.2026.05.021)

Wasserman J B, Bustos K M, Coombs S D, Cronan C M, Dimmitt S K, Leberman J R, Tomaka V A and Wasserman P 2022 Effect of slit lamp table design on neck position and the prevalence of neck pain in eye care professionals Work 72 181–188 (doi: 10.3233/WOR-205141)

Xie J S et al 2026 A scoping review of ergonomics in ophthalmology: Working in pain Am. J. Ophthalmol. 282 433–457 (doi: 10.1016/j.ajo.2025.11.005)

